# Single-instrument Mendelian randomization of cardiac splicing tests locus overlap, not causation: a transcriptome-wide calibration study in atrial fibrillation

**DOI:** 10.64898/2026.12.02.26369292

**Authors:** Yujiao Zhang, Xu Yang, Shirui Li, Xiaohong Gu, Huanmei Du, Huizi Feng, Yankai Guo, Baopeng Tang, Jiang-Hua Zhang

## Abstract

Mendelian randomization (MR) using molecular quantitative trait loci (QTLs) as instruments is widely applied to nominate candidate causal genes, and single-instrument associations are routinely reported as hits. With one instrument, the MR z-statistic is algebraically identical to that instrument’s own association with the outcome (z_MR ≡ z_outcome), so a single-instrument “significant” gene restates locus overlap rather than testing causation — the TBX5 MR z-statistic (10.348) equals its instrument’s own atrial-fibrillation (AF) z-statistic. We make this explicit and quantify it across a transcriptome-wide splicing-QTL MR study of AF (GTEx v8 heart sQTLs; FinnGen R11, 287,805 individuals, 55,853 cases): all 46 Bonferroni-passing gene associations were single-instrument; multi-instrument MR across 59 atrial and 50 ventricular genes yielded nothing after Bonferroni correction; and the quantified null boundary (median minimum detectable OR 1.076 and 1.069 per 1.0 SD) excludes OR > 1.2 for 95% of genes. AF GWAS variants are nonetheless enriched among cardiac splicing-regulatory variants (10.6-fold; Fisher’s exact test p = 3.3 × 10^-9^; 12 variants at 10 loci), and a tiered reporting framework turns this overlap into reusable annotation: genetically regulated cardiac splicing annotates AF loci rather than constituting an independent causal pathway within the detectable range.

## Introduction

Atrial fibrillation (AF) is the most common sustained cardiac arrhythmia and a major source of stroke, heart failure and mortality. Genome-wide association studies (GWAS) have mapped dozens of AF loci[1,2,3], and the overwhelming majority of associated variants lie outside protein-coding exons, so the chain from locus to effector gene to mechanism remains largely unexplained. Alternative splicing is a principal route through which non-coding variation shapes gene function: a substantial fraction of disease-associated variants perturb splicing regulation[4]. Splicing degree — the proportion of intron excision within a cluster of alternatively spliced introns — can be quantified reproducibly from RNA-seq with methods such as LeafCutter[5], and the Genotype-Tissue Expression (GTEx) project (v8) mapped splicing quantitative trait loci (sQTLs) in two heart compartments[6]; genetically predicted splicing degree is therefore a measurable, heritable intermediate phenotype sitting directly on the non-coding path from AF variants to cardiac biology.

Meanwhile, Mendelian randomization (MR) using molecular quantitative trait loci (QTLs) as instruments is widely applied at the expression level, including for cardiac traits and AF[7,8,9], and a substantial share of published molecular-QTL MR findings are single-instrument associations reported as candidate causal genes; MR at the splicing layer remains rare[10,11], and for AF a systematic transcriptome-wide test of genetically regulated splicing has not been reported. The reporting convention has outpaced the design’s diagnostic capacity, and this mismatch is what a calibration study addresses.

Two distinct questions must not be conflated throughout this work. Differential-splicing comparisons between AF and sinus-rhythm tissue — including a preliminary rMATS dataset from our group — ask whether splicing differs between disease states; MR asks whether genetically predicted splicing differences cause disease; and a gene classified as “splice-only” in our framework (non-eGene, no usable expression-level instrument) is a statement about statistical detectability of expression regulation in a reference dataset, not a claim that its expression is unchanged in AF. A second distinction is algebraic rather than conceptual: with exactly one instrument, the MR z-statistic is identical to that instrument’s own association with the outcome (z_MR ≡ z_outcome), so no single-instrument result, however significant, can distinguish causation from locus overlap (Methods).

Here we performed a transcriptome-wide, two-tissue sQTL MR study of AF, combining GTEx v8 heart sQTLs (atrial appendage and left ventricle) with FinnGen R11 as the discovery outcome and two independent AF GWAS for replication. This is a calibration study: it does not depend on positive findings for its contribution. We make explicit and quantify three things. First, the consequence of the single-instrument identity across 4,607 gene–tissue estimates: every Bonferroni-passing association (46 of 46) is single-instrument, and its significance restates the instrument’s own AF association (worked example: TBX5, z = 10.348). Second, an operational tiered criterion: genes with ≥2 instruments can self-check pleiotropy and are the only layer entitled to causal language; single-instrument genes are annotation; genes without instruments are untestable. Third, the quantified boundary of the resulting null: median minimum detectable OR 1.076 and 1.069 per 1.0 SD of splicing degree, with 95% of genes excluding OR > 1.2. A tiered estimation framework separates multi-instrument causal estimates from single-instrument annotations, with pre-specified multiple-testing and exclusion rules.

## Results

### Study design and instrument construction

Of 12,173 (atrial appendage) and 11,164 (left ventricle) GTEx v8 intron clusters tested, 3,055 and 2,357 genes were significant splicing genes (q ≤ 0.05); the remaining 9,118 and 8,807 rows failed the q-value threshold with exclusion lists retained. Conditional-independent sQTL signals provided instruments for 3,003 atrial and 2,326 ventricular genes, and the strongest single variant was used as a fallback instrument for the remaining 52 and 31 genes, yielding 3,160 and 2,449 candidate instruments. Harmonisation against FinnGen R11 I9_AF by pure allele-string comparison (both datasets are GRCh38; no liftover) retained 2,655 instruments covering 2,593 genes in atrial appendage and 2,066 instruments covering 2,014 genes in left ventricle (Table 1), giving 4,607 gene–tissue estimates. Genes were tiered by instrument count: 59 atrial and 50 ventricular genes had ≥2 instruments (Tier A; 121 and 102 instruments), 2,534 and 1,964 genes had exactly one instrument (Tier B), and 458 and 339 genes had none after pre-specified harmonisation guards (Tier C). No external linkage disequilibrium (LD) clumping was performed (Methods). Figure 1 summarises the design; the participant and data flow, following the STROBE-MR guideline[12], is shown in Supplementary Fig. S1.

**Figure 1.**
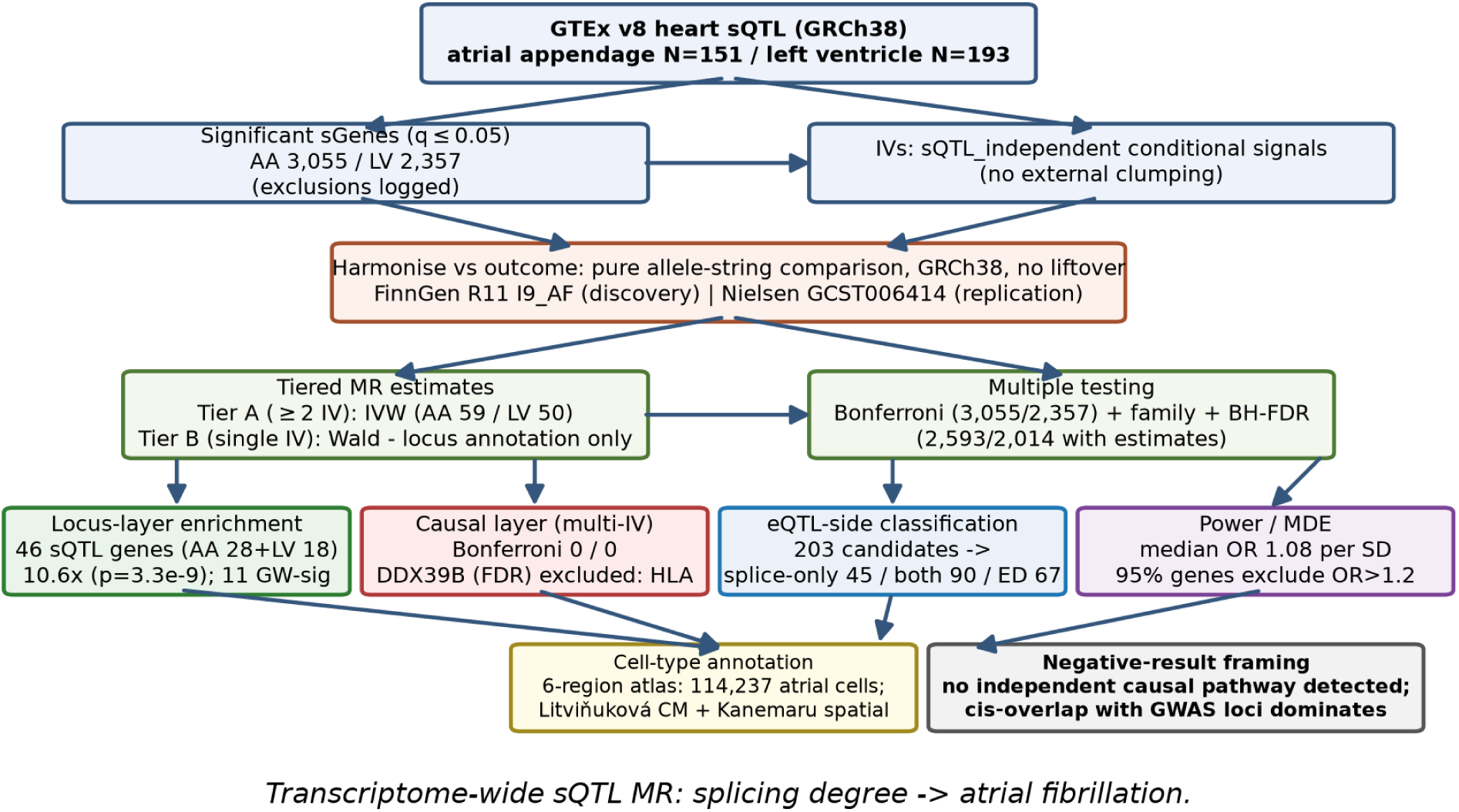
Study design. Overview of the two-sample sQTL Mendelian randomization framework. Exposures: GTEx v8 heart sQTLs for atrial appendage (N = 151, assumed) and left ventricle (N = 193, assumed), with 3,055 and 2,357 significant splicing genes (q ≤ 0.05). Instruments: sQTL_independent conditional signals without external LD clumping. Outcome: FinnGen R11 I9_AF (287,805 individuals; 55,853 cases) for discovery, with Nielsen and Roselli as replication cohorts; harmonisation by pure allele-string comparison on GRCh38. Estimation is tiered (Tier A ≥2 instruments: IVW primary; Tier B single instrument: Wald, locus-annotation only; Tier C: no estimate) with Bonferroni, family-wise and Benjamini–Hochberg correction. Downstream: locus-level enrichment, multi-instrument causal testing, expression-side classification (203 candidates), power analysis and cell-type annotation.

**Table 1.** Data and instrument overview.

| **Quantity** | **Atrial appendage** | **Left ventricle** |
|---|---|---|
| GTEx v8 donors (assumed) | 151 | 193 |
| Intron clusters tested | 12,173 | 11,164 |
| Significant splicing genes (q ≤ 0.05) | 3,055 | 2,357 |
| Genes with conditional-independent sQTL signals | 3,003 | 2,326 |
| Genes with fallback single-variant instrument | 52 | 31 |
| Candidate instruments | 3,160 | 2,449 |
| Instruments after harmonisation vs FinnGen R11 I9_AF | 2,568 present / 2,655 gene–instrument pairs | 2,066 |
| Genes with ≥1 harmonised instrument | 2,593 | 2,014 |
| Tier A genes (≥2 instruments) / instruments | 59 / 121 | 50 / 102 |
| Tier B genes (single instrument) | 2,534 | 1,964 |
| Tier C genes (no instrument) | 458 | 339 |

Discovery outcome: FinnGen R11 I9\_AF, N = 287,805 (55,853 cases, 231,952 controls). Replication: Nielsen GCST006414 (33,725,319 variants); secondary sensitivity: Roselli GCST006061 (non-palindromic instruments only).

### AF GWAS variants are enriched at cardiac splicing-regulatory variants

Among the 21,302,403 variants tested in FinnGen R11 I9_AF, 2,568 atrial sQTL instruments (0.0121%) were present, and 9,421 variants were genome-wide significant (P < 5 × 10^-8^). Twelve of the 2,568 instruments were themselves genome-wide significant for AF (13 gene–instrument pairs involving 12 distinct variants), aggregating at 10 distinct loci under both ±500 kb and ±1 Mb clustering. Because instruments are a tiny fraction of tested variants (0.0121%) and genome-wide significant variants are 0.0442% of tested variants, this overlap corresponds to a 10.6-fold enrichment (odds ratio 10.6; Fisher’s exact test p = 3.3 × 10^-9^; two-by-two table 12 / 9,409 / 2,556 / 21,290,426; Fig. 2). At the gene level, 46 associations passed Bonferroni correction (28 atrial and 18 ventricular genes; Table 2), all of them single-instrument (Tier B). For every such association the MR p-value equals the instrument’s own AF association p-value by construction (single-instrument identity; Methods), illustrated by TBX5 in atrial appendage, where the MR z-statistic (10.348) numerically equals the instrument’s AF z-statistic. Eleven of the 28 atrial hit genes carried a genome-wide significant instrument; one further genome-wide significant atrial instrument (rs492899, chr6:31965741, in the STK19 region) mapped to a gene outside the hit set. These 46 associations therefore annotate cis overlap between cardiac sQTLs and AF GWAS loci; they are not evidence that splicing regulation causes AF.

**Figure 2.**
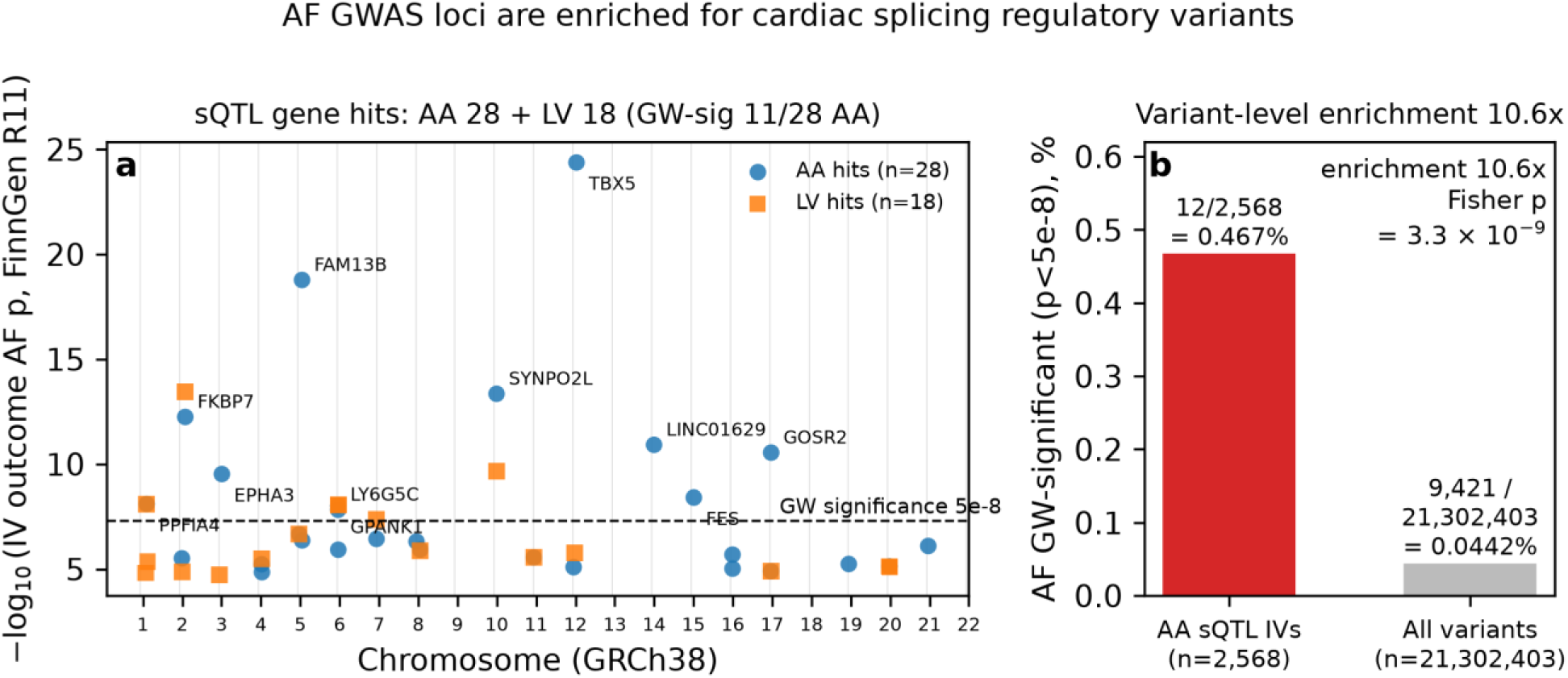
AF GWAS variants are enriched at cardiac splicing-regulatory variants. **a**, Lead instruments of the 46 Bonferroni-passing genes (28 atrial, circles; 18 ventricular, squares) plotted by chromosomal position (GRCh38) against their association with AF in FinnGen R11 (−log₁₀ p); dashed line, genome-wide significance (p < 5 × 10^-8^); the 12 genome-wide significant variants (10 loci) sit at the top and are annotated by gene. **b**, Percentage of variants that are AF genome-wide significant among atrial sQTL instruments (12/2,568 = 0.467%) versus among all FinnGen-tested variants (9,421/21,302,403 = 0.0442%); enrichment 10.6-fold; Fisher’s exact test p = 3.3 × 10^-9^.

**Table 2.** MR main results. **Panel A. Tier A (≥2 instruments), IVW primary estimates. Panel B. Tier B (single instrument), Bonferroni-passing associations (46).** Estimate: log-OR per 1.0 SD of splicing degree. By construction, for every row the MR p-value equals the instrument’s own AF association p-value (single-instrument identity); these are locus-overlap annotations, not causal evidence.

| **Panel A. Tier A (≥2 instruments), IVW primary estimates.** |  |  |  |  |  |  |  |
| **Tissue** | **Genes** | **Instruments** | **Methods** | **Bonferroni hits** | **BH-FDR hits (Tier A)** |  |  |
|---|---|---|---|---|---|---|---|
| Atrial appendage | 59 | 121 | IVW; weighted median (n≥3); MR-Egger, intercept, weighted mode (n≥3); Q; LOO (n≥2); MR-PRESSO pre-specified (n≥4, zero triggers); Steiger | 0 | 0 |  |  |
| Left ventricle | 50 | 102 | Same | 0 | 0 (DDX39B q = 0.021 excluded: HLA region; replication direction reversed) |  |  |
| **Panel B. Tier B (single instrument), Bonferroni-passing associations (46).** Estimate: log-OR per 1.0 SD of splicing degree. By construction, for every row the MR p-value equals the instrument’s own AF association p-value (single-instrument identity); these are locus-overlap annotations, not causal evidence. |  |  |  |  |  |  |  |
| **Tissue** | **Gene** | **Instrument** | **Estimate** | **SE** | **MR p** | **Bonferroni p** | **BH q** |
| Atrial appendage | TBX5 | rs1946293 | -0.222 | 0.021 | 4.25 × 10<sup>-25</sup> | 1.3 × 10<sup>-21</sup> | 1.1 × 10<sup>-21</sup> |
| Atrial appendage | FAM13B | rs574293775 | +0.201 | 0.022 | 1.68 × 10<sup>-19</sup> | 5.13 × 10<sup>-16</sup> | 2.18 × 10<sup>-16</sup> |
| Atrial appendage | SYNPO2L | rs3740293 | +0.141 | 0.019 | 4.45 × 10<sup>-14</sup> | 1.36 × 10<sup>-10</sup> | 3.85 × 10<sup>-11</sup> |
| Atrial appendage | FKBP7 | rs6704545 | -0.102 | 0.014 | 5.67 × 10<sup>-13</sup> | 1.73 × 10<sup>-9</sup> | 3.68 × 10<sup>-10</sup> |
| Atrial appendage | LINC01629 | rs10873298 | -0.095 | 0.014 | 1.21 × 10<sup>-11</sup> | 3.71 × 10<sup>-8</sup> | 6.3 × 10<sup>-9</sup> |
| Atrial appendage | GOSR2 | rs1838105 | -0.171 | 0.026 | 2.87 × 10<sup>-11</sup> | 8.75 × 10<sup>-8</sup> | 1.24 × 10<sup>-8</sup> |
| Atrial appendage | EPHA3 | rs7633500 | -0.114 | 0.018 | 3.01 × 10<sup>-10</sup> | 9.2 × 10<sup>-7</sup> | 1.12 × 10<sup>-7</sup> |
| Atrial appendage | FES | rs8032315 | -0.078 | 0.013 | 3.93 × 10<sup>-9</sup> | 1.2 × 10<sup>-5</sup> | 1.27 × 10<sup>-6</sup> |
| Atrial appendage | PPFIA4 | rs11580190 | +0.072 | 0.012 | 7.9 × 10<sup>-9</sup> | 2.41 × 10<sup>-5</sup> | 2.28 × 10<sup>-6</sup> |
| Atrial appendage | GPANK1 | rs3763295 | +0.066 | 0.011 | 9.72 × 10<sup>-9</sup> | 2.97 × 10<sup>-5</sup> | 2.52 × 10<sup>-6</sup> |
| Atrial appendage | LY6G5C | rs4711274 | +0.060 | 0.011 | 1.49 × 10<sup>-8</sup> | 4.54 × 10<sup>-5</sup> | 3.51 × 10<sup>-6</sup> |
| Atrial appendage | ZNF131 | rs71627581 | +0.066 | 0.013 | 2.19 × 10<sup>-7</sup> | 6.69 × 10<sup>-4</sup> | 4.73 × 10<sup>-5</sup> |
| Atrial appendage | SUN1 | rs7809344 | +0.098 | 0.019 | 3.68 × 10<sup>-7</sup> | 1.12 × 10<sup>-3</sup> | 7.33 × 10<sup>-5</sup> |
| Atrial appendage | HDAC3 | rs251019 | +0.098 | 0.019 | 4.33 × 10<sup>-7</sup> | 1.32 × 10<sup>-3</sup> | 8.01 × 10<sup>-5</sup> |
| Atrial appendage | XPO7 | rs6998692 | +0.140 | 0.028 | 4.92 × 10<sup>-7</sup> | 1.5 × 10<sup>-3</sup> | 8.5 × 10<sup>-5</sup> |
| Atrial appendage | HMGN1 | rs2249666 | +0.103 | 0.021 | 7.96 × 10<sup>-7</sup> | 2.43 × 10<sup>-3</sup> | 1.29 × 10<sup>-4</sup> |
| Atrial appendage | PTK2 | rs13275969 | -0.100 | 0.021 | 1.18 × 10<sup>-6</sup> | 3.62 × 10<sup>-3</sup> | 1.73 × 10<sup>-4</sup> |
| Atrial appendage | CDKN1A | rs3176320 | +0.146 | 0.030 | 1.2 × 10<sup>-6</sup> | 3.67 × 10<sup>-3</sup> | 1.73 × 10<sup>-4</sup> |
| Atrial appendage | DDX19A | rs62050276 | -0.038 | 0.008 | 2.07 × 10<sup>-6</sup> | 6.32 × 10<sup>-3</sup> | 2.83 × 10<sup>-4</sup> |
| Atrial appendage | H19 | rs72846724 | -0.056 | 0.012 | 2.82 × 10<sup>-6</sup> | 8.61 × 10<sup>-3</sup> | 3.66 × 10<sup>-4</sup> |
| Atrial appendage | ANXA4 | rs2228203 | -0.073 | 0.016 | 3.11 × 10<sup>-6</sup> | 9.49 × 10<sup>-3</sup> | 3.84 × 10<sup>-4</sup> |
| Atrial appendage | MAN2B1 | rs8107642 | +0.110 | 0.024 | 5.79 × 10<sup>-6</sup> | 1.77 × 10<sup>-2</sup> | 6.73 × 10<sup>-4</sup> |
| Atrial appendage | MANBA | rs223492 | -0.065 | 0.014 | 5.97 × 10<sup>-6</sup> | 1.82 × 10<sup>-2</sup> | 6.73 × 10<sup>-4</sup> |
| Atrial appendage | CTSZ | rs9760 | -0.036 | 0.008 | 7.51 × 10<sup>-6</sup> | 2.29 × 10<sup>-2</sup> | 8.11 × 10<sup>-4</sup> |
| Atrial appendage | GOLT1B | rs11046092 | +0.113 | 0.025 | 8.19 × 10<sup>-6</sup> | 2.5 × 10<sup>-2</sup> | 8.49 × 10<sup>-4</sup> |
| Atrial appendage | IST1 | rs12445564 | -0.124 | 0.028 | 9.64 × 10<sup>-6</sup> | 2.95 × 10<sup>-2</sup> | 9.62 × 10<sup>-4</sup> |
| Atrial appendage | GSDMB | rs4795399 | +0.069 | 0.016 | 1.28 × 10<sup>-5</sup> | 3.92 × 10<sup>-2</sup> | 1.23 × 10<sup>-3</sup> |
| **Tissue** | **Gene** | **Instrument** | **Estimate** | **SE** | **MR p** | **Bonferroni p** | **BH q** |
| Atrial appendage | CAMK2D | rs11098193 | -0.062 | 0.014 | 1.42 × 10<sup>-5</sup> | 4.34 × 10<sup>-2</sup> | 1.32 × 10<sup>-3</sup> |
| Left ventricle | FKBP7 | rs6726043 | -0.161 | 0.021 | 3.46 × 10<sup>-14</sup> | 8.15 × 10<sup>-11</sup> | 6.96 × 10<sup>-11</sup> |
| Left ventricle | SYNPO2L | rs4745719 | -0.127 | 0.020 | 2.13 × 10<sup>-10</sup> | 5.03 × 10<sup>-7</sup> | 2.15 × 10<sup>-7</sup> |
| Left ventricle | PPFIA4 | rs11580190 | +0.136 | 0.024 | 7.9 × 10<sup>-9</sup> | 1.86 × 10<sup>-5</sup> | 3.46 × 10<sup>-6</sup> |
| Left ventricle | LY6G5C | rs2242658 | +0.074 | 0.013 | 8.6 × 10<sup>-9</sup> | 2.03 × 10<sup>-5</sup> | 3.46 × 10<sup>-6</sup> |
| Left ventricle | GPANK1 | rs2242658 | +0.053 | 0.009 | 8.6 × 10<sup>-9</sup> | 2.03 × 10<sup>-5</sup> | 3.46 × 10<sup>-6</sup> |
| Left ventricle | SUN1 | rs74742245 | +0.079 | 0.014 | 4.36 × 10<sup>-8</sup> | 1.03 × 10<sup>-4</sup> | 1.46 × 10<sup>-5</sup> |
| Left ventricle | ZNF131 | rs71627581 | +0.088 | 0.017 | 2.19 × 10<sup>-7</sup> | 5.16 × 10<sup>-4</sup> | 6.29 × 10<sup>-5</sup> |
| Left ventricle | PTK2 | rs13268718 | -0.158 | 0.033 | 1.34 × 10<sup>-6</sup> | 3.17 × 10<sup>-3</sup> | 3.38 × 10<sup>-4</sup> |
| Left ventricle | NACA | rs10876914 | +0.355 | 0.074 | 1.68 × 10<sup>-6</sup> | 3.96 × 10<sup>-3</sup> | 3.75 × 10<sup>-4</sup> |
| Left ventricle | H19 | rs72846724 | -0.054 | 0.012 | 2.82 × 10<sup>-6</sup> | 6.65 × 10<sup>-3</sup> | 5.68 × 10<sup>-4</sup> |
| Left ventricle | CAMK2D | rs6816233 | -0.085 | 0.018 | 3.32 × 10<sup>-6</sup> | 7.82 × 10<sup>-3</sup> | 6.07 × 10<sup>-4</sup> |
| Left ventricle | OBSCN | rs1771484 | +0.059 | 0.013 | 4.5 × 10<sup>-6</sup> | 1.06 × 10<sup>-2</sup> | 7.54 × 10<sup>-4</sup> |
| Left ventricle | CTSZ | rs9760 | -0.031 | 0.007 | 7.51 × 10<sup>-6</sup> | 1.77 × 10<sup>-2</sup> | 1.14 × 10<sup>-3</sup> |
| Left ventricle | MIR1-1HG | rs35523882 | -0.112 | 0.025 | 7.92 × 10<sup>-6</sup> | 1.87 × 10<sup>-2</sup> | 1.14 × 10<sup>-3</sup> |
| Left ventricle | GSDMB | rs4795399 | +0.052 | 0.012 | 1.28 × 10<sup>-5</sup> | 3.03 × 10<sup>-2</sup> | 1.72 × 10<sup>-3</sup> |
| Left ventricle | ANXA4 | rs7561890 | +0.057 | 0.013 | 1.42 × 10<sup>-5</sup> | 3.34 × 10<sup>-2</sup> | 1.78 × 10<sup>-3</sup> |
| Left ventricle | KIFAP3 | rs618692 | +0.111 | 0.026 | 1.56 × 10<sup>-5</sup> | 3.67 × 10<sup>-2</sup> | 1.84 × 10<sup>-3</sup> |
| Left ventricle | RAF1 | rs9856899 | +0.063 | 0.015 | 1.95 × 10<sup>-5</sup> | 4.6 × 10<sup>-2</sup> | 2.18 × 10<sup>-3</sup> |

### Multi-instrument estimates show no robust effects

For the 109 Tier A genes (59 atrial, 50 ventricular), inverse-variance-weighted (IVW) primary estimates showed no gene passing Bonferroni correction in either tissue (0/59 and 0/50). Across all 4,607 gene–tissue estimates, Benjamini–Hochberg FDR < 0.05 occurred for 99 atrial and 70 ventricular genes, but within Tier A the only FDR hit was DDX39B (left ventricle; q = 0.021), which lies in the HLA region and whose two instruments reversed direction in the replication cohort; it was excluded under pre-specified rules and is treated here as annotation, not evidence. Sensitivity estimators available for genes with ≥3 instruments (weighted median, MR-Egger with intercept, weighted mode), Cochran’s Q heterogeneity, leave-one-out analyses (n ≥ 2; Supplementary Fig. S3) and Steiger directionality did not overturn the null conclusion (Supplementary Table 1). MR-PRESSO was pre-specified for genes with ≥4 instruments, but no gene reached that threshold (zero triggers). Steiger direction (cis-to-outcome ordering) was stable across a three-by-three grid of assumed GTEx sample sizes and AF prevalence values, with zero direction reversals among 41,463 gene–tissue sensitivity rows. Figure 3 shows the Tier A forest plot; Supplementary Fig. S2 shows all estimates.

**Figure 3.**
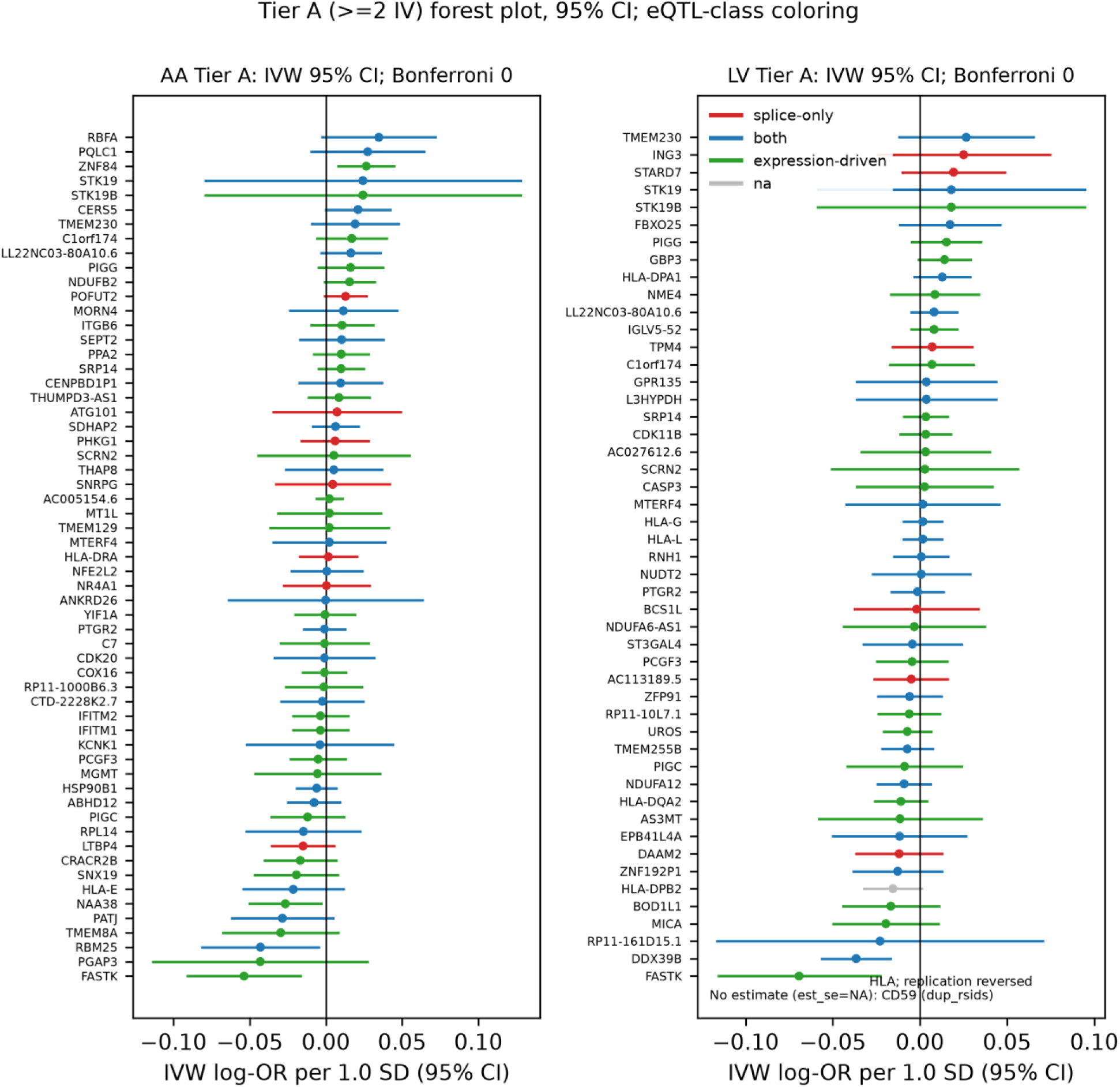
Multi-instrument (Tier A) MR estimates. Forest plot of IVW estimates (log-OR per 1.0 SD of splicing degree, 95% confidence intervals) for Tier A genes with ≥2 instruments: atrial appendage (59 genes) and left ventricle (50 genes). Genes without an estimate (missing instrument-level standard error) are noted within the panel. Colours indicate expression-side class (splice-only, both, expression-driven, not annotatable). DDX39B (left ventricle) is annotated with its pre-specified exclusion reasons (HLA region; replication direction reversed). No Tier A gene passed Bonferroni correction in either tissue.

### Replication in independent AF GWAS

In Nielsen et al.[1] (33,725,319 variants, author-provided summary statistics), 2,626 atrial and 2,040 ventricular instruments were judgeable. Effect direction agreed for 1,564 (59.6%) atrial and 1,172 (57.5%) ventricular instruments; p < 0.05 for 352 and 269; and both criteria held for 275 and 203 instruments. At the gene level (lead instrument same direction and p < 0.05), 271 of 2,593 atrial (10.5%), 199 of 2,014 ventricular (9.9%) and 470 of 4,607 total (10.2%) estimates replicated. Roselli et al.[2] restricted to non-palindromic instruments gave a similar background (3,724 judgeable instruments, 368 replicated, 359 lead-instrument genes). For the 45 splice-only genes (below), 12 of 45 (26.7%) replicated in Nielsen. A panel of 78 AF-relevant host genes (Methods) showed 10/78 replication (lead instrument: 6/73 atrial and 9/51 ventricular; Roselli: 4/73 and 5/51); lead-instrument direction agreement was 45/73 (61.6%) atrial and 30/51 (58.8%) ventricular. Across the 46 host genes with estimates in both tissues, 38 were direction-concordant and 8 discordant. The three multi-instrument host genes (MTERF4, PCGF3, THUMPD3-AS1) had null MR estimates (p = 0.32–0.94) and no replication. Seven host genes per tissue showed nominal p < 0.05, all single-instrument and therefore annotation-layer only; ACSS3, PIGQ, PNKP and NDUFAF6 (positive estimates) and ZNF717 (negative estimates) were direction-concordant across tissues, and NACA (left ventricle; Bonferroni p = 0.0040) was the only host gene passing Bonferroni. No host gene fell within an AF-locus ±1 Mb window or the HLA/ABO pleiotropy regions. Supplementary Fig. S4 shows cross-tissue estimate consistency; Supplementary Table 2 lists the replication layers.

### Expression-side classification identifies a splice-only channel

We classified 203 unique candidate genes — the union of Tier A (109), Tier B Bonferroni hits (46) and the host panel (78) — by the expression side, using GTEx v8 eQTL records: 67 expression-driven, 90 both, 45 splice-only and 1 not annotatable (HLA-DPB2, two ventricular instruments but no eQTL record in either tissue). A gene is splice-only when its eGenes record exists but q > 0.05, or it has no record and is not an eGene; in either case the expression side provides no usable instrument, and the splicing layer is the only accessible channel. The 45 splice-only genes comprise 25 genes splice-only in both tissues, 14 splice-only in one tissue and not annotatable in the other, and 6 the reverse. We emphasise the definition boundary: splice-only reflects limited expression-regulation detectability in the reference eQTL dataset, not unchanged expression in AF. Table 3 cross-tabulates class against tier and against replication; Supplementary Fig. S5 compares the classes.

**Table 3.**
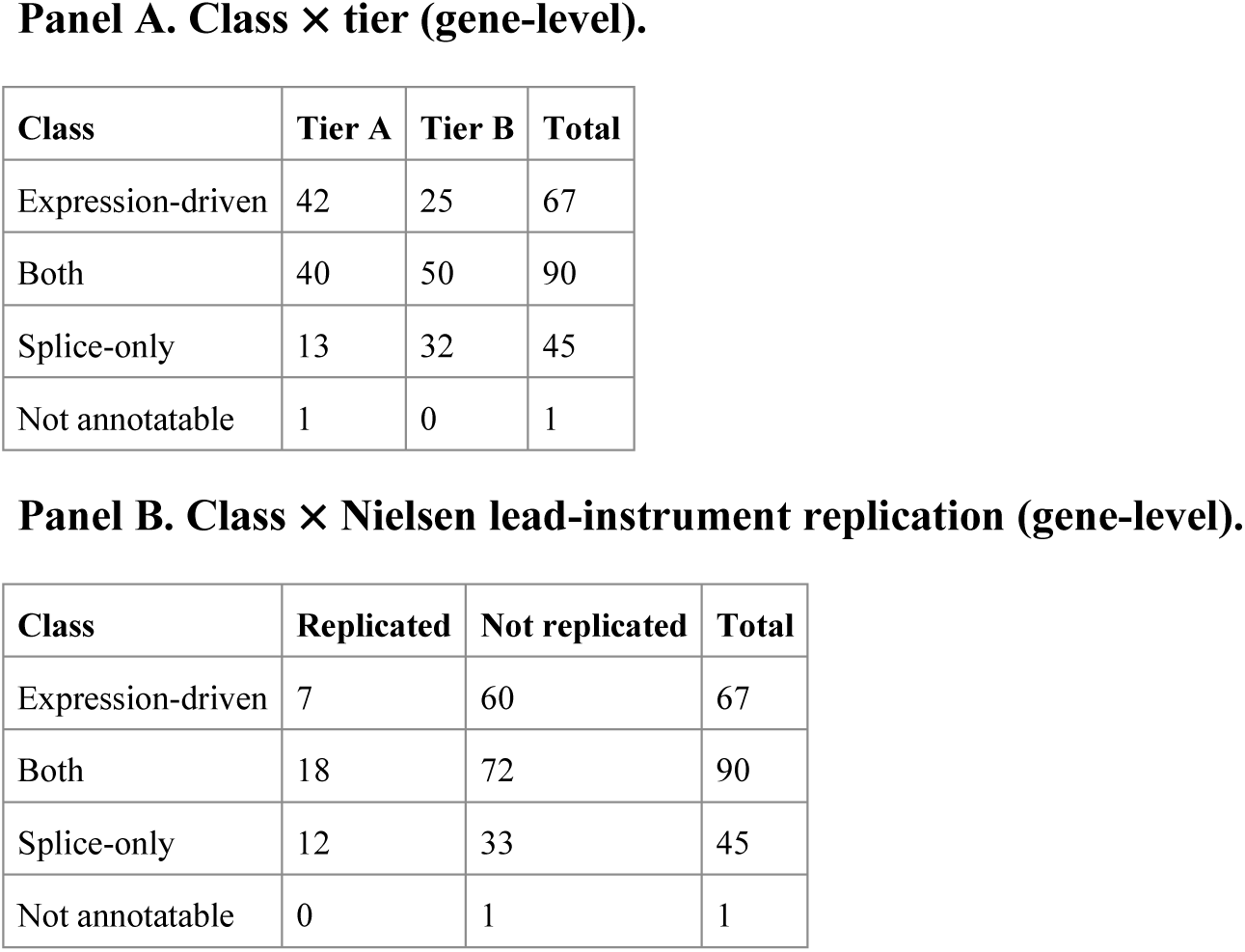
Expression-side classification of the 203 candidate genes. **Panel A. Class × tier (gene-level). Panel B. Class × Nielsen lead-instrument replication (gene-level).**

| **Panel A. Class × tier (gene-level).** |  |  |  |
| **Class** | **Tier A** | **Tier B** | **Total** |
|---|---|---|---|
| Expression-driven | 42 | 25 | 67 |
| Both | 40 | 50 | 90 |
| Splice-only | 13 | 32 | 45 |
| Not annotatable | 1 | 0 | 1 |
| **Panel B. Class × Nielsen lead-instrument replication (gene-level).** |  |  |  |
| **Class** | **Replicated** | **Not replicated** | **Total** |
| Expression-driven | 7 | 60 | 67 |
| Both | 18 | 72 | 90 |
| Splice-only | 12 | 33 | 45 |
| Not annotatable | 0 | 1 | 1 |

Class precedence: expression-driven > both > splice-only > not annotatable. Splice-only = eGenes record with q > 0.05, or no record and not an eGene (no expression-side instrument); this reflects expression-regulation detectability in the reference dataset, not unchanged expression in AF. The not-annotatable gene is HLA-DPB2.

### Candidate genes are broadly expressed across cardiac cell types

Using the full six-region adult human heart atlas[13] (486,134 cells; atrial subset 114,237 cells: left atrium 72,734, right atrium 41,503; ventricular control 371,897), 42/45 splice-only, 78/90 both and 61/67 expression-driven genes were matched (21 genes absent from both atlases). Fisher enrichment of high-expression cells (background: genes expressed in ≥10 cells per region; high expression: 75th percentile within cell type) showed significant enrichment of all three gene sets in all four major atrial classes — cardiomyocytes (23,483 cells), fibroblasts (21,306), endothelial cells (22,756) and immune cells (14,266): splice-only odds ratios 6.71/5.42/4.42/5.41, both 5.10/5.10/5.70/4.33, expression-driven 4.09/4.09/8.85/4.71, all Benjamini–Hochberg q < 0.05 (Supplementary Fig. S6). Without class aggregation, the splice-only set was significantly enriched in all 26 atrial cell types present (odds ratios 3.1–6.7; q 3.3 × 10^-8^ – 3.2 × 10^-4^), with left–right atrial consistency (per-cell-type expression Spearman, median 0.94, range 0.74–0.99; Supplementary Fig. S8). The ventricular control reproduced the pattern (splice-only odds ratios 5.4–7.5; Supplementary Fig. S7). Sensitivity analyses in a spatial multiomics atlas[14] — compartment-level expression enrichment and abundance correlations — likewise showed no compartment-specific pattern.

Candidate genes are thus broadly expressed across cardiac cell types, and we found no support for cell-type-specific splicing regulation.

### Power to detect or exclude effects

For each gene we computed the minimum detectable odds ratio (MDE) at 80% power under Bonferroni-adjusted α (Methods): the median MDE was 1.076 per 1.0 SD of splicing degree (atrial) and 1.069 (ventricular), and 95% of genes had MDE < 1.2 (94.9% atrial, 93.9% ventricular; Supplementary Table 3). This study is therefore a limited (second-type) null: moderate-to-large effects (OR ≥ ∼1.2 per SD) are excluded for the vast majority of genes, whereas effects with OR between 1.0 and 1.2 per SD remain undetectable at the pre-specified significance level (Fig. 4).

**Figure 4.**
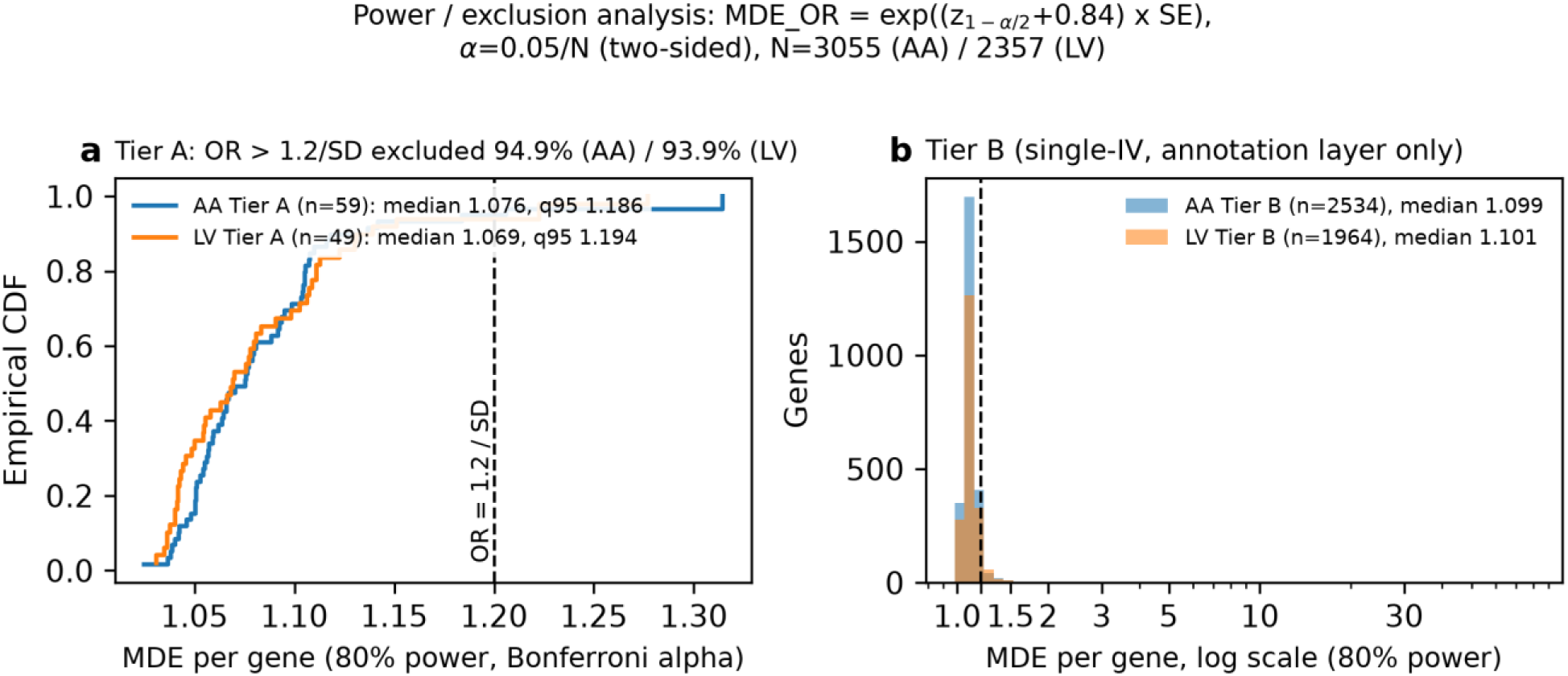
Power to detect or exclude effects. Minimum detectable OR at 80% power under two-sided Bonferroni α = 0.05/N (atrial N = 3,055; ventricular N = 2,357; z thresholds unchanged): MDE_OR = exp((z_{1−α/2} + 0.84) × SE). **a**, Empirical cumulative distribution of per-gene MDE for Tier A genes: medians 1.076 (atrial) and 1.069 (ventricular); dashed line, OR = 1.2 per 1.0 SD, excluded for 94.9% (atrial) and 93.9% (ventricular) of genes. **b**, Distribution of per-gene MDE for Tier B genes (log scale); single-instrument estimates are annotation-layer only.

## Discussion

This study contributes a calibration, not a discovery claim. The single-instrument identity — with one instrument, the MR z-statistic algebraically equals the instrument’s own outcome association — is a textbook-level fact implicit in the ratio estimator of instrumental-variable analysis[15]; we do not claim it as new. What we make explicit and quantify is its consequence at transcriptome scale: across the 4,607 gene–tissue estimates of this study, every association surviving Bonferroni correction (46 of 46) is single-instrument, and each restates its instrument’s own AF association (worked example: TBX5, MR z = 10.348). We also convert the identity into an operational tiered criterion — genes with ≥2 instruments can self-check pleiotropy and are the only layer entitled to causal language; single-instrument genes are annotation; genes without instruments are untestable — and we quantify the boundary of the resulting null (median minimum detectable OR 1.076 and 1.069 per 1.0 SD; 95% of genes exclude OR > 1.2). Within the detectable range, genetically regulated cardiac splicing is an annotation dimension of AF genetic architecture dominated by cis overlap with GWAS loci, not an independent causal pathway.

A substantial literature applies molecular-QTL MR to complex traits and reports single-instrument associations among nominated genes, including for cardiac traits and AF[7,8,9]; the identity quantified here applies to each such result regardless of tissue, exposure layer or outcome. The practical reading is direct: a significant single-instrument result is valid evidence that the instrument’s locus overlaps the outcome’s genetic architecture — useful annotation — and by itself it cannot rank a gene as causal. Multi-instrument designs with explicit sensitivity estimators, together with quantified power, are the reporting standard that causal language requires; the tiered framework used here is one concrete instantiation. Conversely, disease-state differential-splicing designs and MR are complementary, and neither substitutes for the other.

The boundary of this contribution should be stated plainly. As a calibration study it neither requires nor delivers a positive biological finding; its cost is that no new candidate gene is nominated, and its resolution is limited by the resources used (small GTEx heart reference samples, no systematic colocalization or SMR, and a discovery-plus-one-replication outcome design; Limitations 1–8). None of these weakens the diagnostic itself, which is reusable for any molecular-QTL MR analysis.

The value of this null lies in its quantification. The 10.6-fold locus-level enrichment and the ∼1.08/SD exclusion threshold jointly constitute a mechanism-annotation result: AF loci pass through splicing regulation, but independent causal contributions of splicing to AF, if any, are smaller than ∼1.08-fold per SD for most genes and cannot be resolved by current heart sQTL resources. The ∼10% background replication of lead instruments in two independent AF GWAS is consistent with a polygenic architecture without strong single-locus splicing effects. For the field, this calibrates inferences from splicing associations towards cardiovascular phenotypes: locus overlap is the default explanation for single-instrument signals, and multi-instrument designs with quantified power should be the standard for causal claims.

Methodologically, this study provides an explicit, measured demonstration of the single-instrument identity: with one instrument, the MR z-statistic algebraically equals the instrument’s own outcome association, so single-instrument “MR significance” in sQTL-MR studies annotates locus overlap — a point also noted in recent brain sQTL colocalisation work[11]. Our tiered reporting (multi-instrument causal estimates; single-instrument annotations; genes without instruments), pre-specified multiple-testing denominators, and pre-specified exclusion rules (the DDX39B case: HLA region plus reversed replication direction) offer a template for transcriptome-wide MR at other molecular phenotypes.

Refining this conclusion requires resources beyond the present design: larger heart-specific sQTL reference panels, full nominal GTEx statistics enabling colocalization and SMR-type analyses, phenome-wide outcome scans for horizontal pleiotropy, and multi-tissue splicing panels. None of these alters the present result; they would sharpen its resolution.

## Limitations

1. Exclusion range is bounded: the median minimum detectable OR was 1.076 (atrial) and 1.069 (ventricular) per 1.0 SD, so only moderate-to-large effects are excluded; effects with OR in (1.0, 1.2) per SD are undetectable.

2. F-statistics were computed only on selected significant pairs and are upward-biased (selection after significance); they cannot support a claim of absence of weak instruments.

3. Steiger directionality relies on assumed GTEx sample sizes (151 and 193) and assumed AF prevalence (0.02); a ±50% sensitivity grid showed zero direction reversals, but the p-values remain assumption-dependent (and are set to missing where summed SNP r² exceeds 1 under LD).

4. No phenome-wide outcome scan was performed (it would require the full FinnGen R11 phenotype set); pleiotropy control is limited to three-region annotation (AF-locus ±1 Mb, HLA chr6:28–34 Mb, ABO chr9:133–136 Mb) and within-tier sensitivity analyses.

5. Colocalization and SMR were not systematically performed because GTEx full nominal statistics are requester-pays (∼690 GB across all tissues); expression-side eQTL classification was used instead.

6. GTEx heart samples are small (atrial appendage N = 151, left ventricle N = 193), limiting sQTL detection power; part of the splice-only set may reflect expression-layer power rather than biology — a definitional boundary, not a biological claim.

7. The replication criterion (lead instrument same direction and p < 0.05) is weak; 12/45 splice-only replication is a background observation, not positive evidence. Roselli served as a secondary, non-palindromic-only sensitivity cohort.

8. The outcome combines a discovery cohort (FinnGen R11) with one replication cohort (Nielsen); no third external AF cohort was used.

## Methods

### Data sources

Exposures were GTEx v8 (release v8; GRCh38/hg38) sQTLs for Heart Atrial Appendage and Heart Left Ventricle. Splicing phenotypes are LeafCutter intron clusters; the trait is splicing degree, the proportion of intron excision, and the sQTL slope is the change in splicing degree per additional copy of the alternative allele. GTEx sample counts were taken as N = 151 (atrial appendage) and N = 193 (left ventricle) (assumed). Per tissue, 12,173 and 11,164 intron clusters were tested; genes with q ≤ 0.05 were significant splicing genes (3,055 and 2,357; the 9,118 and 8,807 excluded rows and reasons are retained in the project records). GTEx v8 eQTL data (eGenes and significant variant–gene pairs) served for expression-side classification. The discovery outcome was FinnGen R11 I9_AF (N = 287,805; 55,853 cases and 231,952 controls; logistic log-OR scale). Replication used Nielsen et al. (GCST006414; 33,725,319 variants)[1], author-provided columns only (all harmonised-imputation hm_* columns disabled; GRCh38 coordinates confirmed by rsID probes), and Roselli et al. (GCST006061)[2] as a secondary sensitivity cohort restricted to non-palindromic instruments; both were obtained through the GWAS Catalog[16]. Single-cell and spatial reference atlases are described below.

### Instrument definition and harmonisation

Instruments were GTEx v8 sQTL_independent conditional signals (3,003 atrial and 2,326 ventricular genes), with the strongest fallback variant used only for genes without independent signals (52 and 31 genes), one instrument cluster per gene. No external LD clumping was performed: the planned external LD reference services were unreachable from the analysis environment, and by pre-specified decision this was demoted to an optional sensitivity layer; conditional independence of GTEx signals within each gene was retained. F-statistics were computed only on the selected significant pairs and are therefore upward-biased; they are reported for completeness and not used to claim absence of weak instruments. Harmonisation against FinnGen was a pure allele-string comparison (both datasets GRCh38; no liftover): rows with identical (reference, alternative) alleles were kept, swapped pairs were flipped, and multiallelic sites were kept when a row exactly matching the GTEx alleles existed (this rule restored 37 gene–instrument rows: 20 atrial, 17 ventricular). Palindromic sites were retained without EAF-based strand inference and flagged for sensitivity stratification. Harmonisation action and mode were logged per row. After harmonisation, 2,655 instruments (2,593 genes) and 2,066 instruments (2,014 genes) entered estimation; genes with no surviving instrument (458 and 339) were recorded without estimates.

### MR estimation and tiering

Genes with ≥2 instruments (Tier A: 59 atrial, 50 ventricular; 121 and 102 instruments) received IVW as the primary estimate[15], with weighted median[17], MR-Egger[18] (including the intercept pleiotropy test) and weighted mode added for genes with ≥3 instruments, Cochran’s Q, and leave-one-out for genes with ≥2 instruments (for 56 atrial and 48 ventricular two-instrument genes, leave-one-out was computed as the single-instrument Wald ratio of the remaining instrument, equivalent to IVW with n = 1, and logged as such). MR-PRESSO[19] was pre-specified for genes with ≥4 instruments; no gene reached this threshold, so it never triggered. Genes with exactly one instrument (Tier B) received Wald ratios only. With a single instrument, the MR estimate and its standard error are algebraically identical to the instrument’s own association with the outcome (z_MR ≡ z_outcome): a “significant” Tier B result restates the instrument’s AF association and is interpreted strictly as locus-overlap annotation, not causal evidence. Directionality was assessed per gene with the Steiger test[20], using assumed GTEx sample sizes and AF prevalence 0.02 (assumed); because LD makes summed single-SNP r² an invalid total, the directionality p-value was set to missing (21 atrial and 12 ventricular genes) while the direction was always reported. A three-by-three sensitivity grid (sample sizes ±50%; prevalence 0.01/0.02/0.03) produced zero direction reversals across 41,463 gene–tissue rows. All MR analyses used TwoSampleMR 0.7.14[21] under R 4.6.2[22].

### Multiple testing

Bonferroni correction used denominators of 3,055 (atrial) and 2,357 (ventricular), the numbers of significant splicing genes per tissue. A family-wise sensitivity correction used doubled denominators (6,110 and 4,714), reflecting that each gene was tested in both tissues. Benjamini–Hochberg FDR[23] used the number of genes with estimates (2,593 atrial, 2,014 ventricular), with an additional within-Tier-A FDR column.

### Variant-level enrichment

The enrichment test used all 21,302,403 variants tested in FinnGen R11 I9_AF. Of the 2,568 atrial sQTL instruments present in FinnGen (0.0121% of tested variants), 12 were genome-wide significant (P < 5 × 10^-8^); 9,421 tested variants were genome-wide significant in total (0.0442%). The two-by-two table (genome-wide significant among instruments 12; genome-wide significant among non-instruments 9,409; non-significant instruments 2,556; remainder 21,290,426) yielded a Fisher’s exact p = 3.3 × 10^-9^ and an odds ratio of 10.6 (10.6-fold enrichment). The 12 variants (13 gene–instrument pairs; two pairs share rs492899 in the STK19 region) cluster to 10 loci under both ±500 kb and ±1 Mb definitions. Instrument-count convention: 2,568 counts atrial sQTL instrument rows present in FinnGen; counting distinct harmonised gene–instrument pairs after deduplication gives 2,549. The same computation under either convention yields an odds ratio of 10.57–10.65 (10.6 to one decimal) with the conclusion unchanged.

### Replication criteria

For each instrument, replication in Nielsen (and Roselli) required β aligned to the GTEx alternative allele with the same sign as the FinnGen effect and p < 0.05. Gene-level replication used the lead instrument only (same direction and p < 0.05). Gene-level replication required the lead instrument (the instrument carried into the gene-level summary) to be matched in the replication cohort, direction-concordant with the FinnGen effect, and to reach p < 0.05 in that cohort; genes whose lead instrument was unmatched were counted as non-replicated. Direction agreement, p < 0.05, and both criteria were reported separately per tissue.

### Host gene panel

A preliminary differential-splicing dataset from our group (rMATS, atrial tissue, AF versus sinus rhythm, 20 AF and 10 sinus-rhythm samples) identified 190 genes with altered splicing but no expression difference between conditions. Of these, 82 are significant atrial splicing genes (62 also ventricular); 78 had harmonised instruments (46 with estimates in both tissues, 27 atrial-only, 5 ventricular-only; 4 genes — CCNL2, PRCD, SDHAP3, ZNF655 — had no instrument in either tissue). This panel is reported in Supplementary Table 4.

### Expression-side classification

The candidate set was the union of Tier A (109 genes), Tier B Bonferroni hits (46) and the host panel (78): 203 unique genes. Each gene was cross-referenced against GTEx v8 eQTL eGenes and significant variant–gene pairs per tissue, with class precedence expression-driven > both > splice-only > not annotatable. Splice-only means an eGenes record with q > 0.05, or no record and not an eGene — in both cases the expression side supports no instrument. Classification and per-gene eQTL-lead AF associations are in Supplementary Table 5.

### Cell-type annotation

The primary annotation used the full six-region adult heart single-nucleus atlas[13]: 486,134 cells × 32,383 genes read in full; atrial subset 114,237 cells (left atrium 72,734; right atrium 41,503), with 27 cell_type labels retained unmerged; ventricular control 371,897 cells. Per region, the background was all genes expressed (non-zero counts) in ≥10 cells (26,182 left-atrial and 25,337 right-atrial background genes); high expression was defined as ≥ the 75th percentile within a cell type; Fisher’s exact tests (sample-based odds ratios) were run per gene set across cell types with Benjamini–Hochberg correction within set, separately for left and right atrium. A four-class focus table aggregated the 27 labels into cardiomyocytes, fibroblasts, endothelial cells and immune cells (atrial class sizes 23,483, 21,306, 22,756 and 14,266), with the label mapping documented. Gene matching was 42/45 (splice-only), 78/90 (both) and 61/67 (expression-driven); 21 genes were absent from both atlases. As sensitivity, a spatial multiomics atlas[14] provided compartment-level expression enrichment and deconvolution-based abundance correlations.

### Power and minimum detectable effect

For each gene, the minimum detectable odds ratio per 1.0 SD of splicing degree was MDE_OR = exp((z_{1−α/2} + z_{0.80}) × est_se) with z_{0.80} = 0.84 and two-sided Bonferroni α = 0.05/N (atrial N = 3,055; ventricular N = 2,357; z_{1−α/2} = 4.3094 and 4.2517, unchanged), where est_se is the per-1.0-SD log-OR standard error. The per-gene table covers all 4,607 estimates (one ventricular gene, CD59, has no estimate and an MDE of NA) and is provided as Supplementary Table 3.

### Pleiotropy-region annotation

Every harmonised instrument was annotated against three pre-defined regions: AF GWAS loci ±1 Mb, HLA (chr6:28–34 Mb) and ABO (chr9:133–136 Mb). Within Tier A, 2 atrial instruments (1 gene, FASTK, at the KCNH2 locus) and 4 ventricular instruments (2 genes, FASTK and RP11-161D15.1, at the HAND2 locus) fell in AF-locus windows; HLA counts were 9 atrial instruments (4 genes: HLA-DRA, HLA-E, STK19, STK19B) and 20 ventricular instruments (10 genes, including DDX39B); no Tier A instrument fell in ABO. Tier B Bonferroni hits GPANK1 and LY6G5C (both tissues) fall in HLA and are flagged for exclusion in interpretation. The full annotation summary is in Supplementary Table 6. No phenome-wide outcome scan was performed.

### Software and reproducibility

Analyses used R 4.6.2[22] with TwoSampleMR 0.7.14[21] and Python 3.12.10 with pandas 3.1.1, NumPy 2.5.4[24], SciPy 1.18.1[25], Matplotlib 3.11.2[26] and anndata 0.13.4. Every step emitted run logs with counts and assertions; all intermediate tables (instrument construction, harmonisation, gene-level summaries, replication layers, classification, cell-type results) are retained and cited as supplementary tables below. The study was reported following STROBE-MR[12]; the completed checklist accompanies the submission.

## Declarations

### Ethics approval and consent to participate

Not applicable. This study is a secondary analysis of publicly available summary-level statistics and published single-cell/spatial reference data; no new human participants or samples were involved.

### Consent for publication

Not applicable.

### Author contributions

Yujiao Zhang: Conceptualization, Data curation, Formal analysis, Methodology, Writing–original draft. Xu Yang: Data curation, Formal analysis, Visualization. Shirui Li: Investigation, Validation. Xiaohong Gu: Resources, Validation. Huanmei Du: Data curation, Validation. Huizi Feng: Methodology, Software. Yankai Guo: Data curation, Validation. Baopeng Tang: Supervision, Resources. Jiang-Hua Zhang: Conceptualization, Supervision, Funding acquisition, Writing–review & editing.

## Acknowledgements

We thank GTEx, FinnGen, the GWAS Catalog and the contributing consortia of the two AF GWAS, and the creators of the single-cell and spatial heart atlases, for making their resources publicly available.

## Data availability

GTEx v8 sQTL significant sets (eGenes, significant variant–gene pairs, independent signals) are publicly available from the GTEx Portal; full nominal GTEx statistics are requester-pay (∼690 GB across all tissues). FinnGen R11 I9_AF summary statistics are available for research use through FinnGen. Nielsen et al. (GCST006414) and Roselli et al. (GCST006061) summary statistics are available from the GWAS Catalog. GTEx v8 eQTL files are available from the GTEx Portal. The single-nucleus heart atlas[13] is available through the CellxGene platform; the spatial multiomics atlas[14] is available as described in that publication. The preliminary rMATS differential-splicing dataset from our group is summarised by gene lists in Supplementary Table 4. All project-level intermediate tables underlying every number in this article are provided as Supplementary Tables 1–6 and in the archived dataset[27]. The analysis code, run logs and derived intermediate tables underlying every number in this article are deposited at Science Data Bank (DOI: 10.57760/sciencedb.01bge; CSTR: 31253.11.sciencedb.01bge)[27].

## Code availability

All analysis code (R and Python scripts covering instrument construction, harmonisation, MR estimation, replication, enrichment, classification, cell-type annotation, power analysis and figures), together with per-step run logs, assertion records, derived intermediate tables and frozen analysis parameters, is archived at Science Data Bank under CC BY 4.0 (DOI: 10.57760/sciencedb.01bge; CSTR: 31253.11.sciencedb.01bge)[27]. No third-party raw summary statistics are redistributed in that archive.

## Data availability

All data sources are publicly available (GTEx Portal; FinnGen; GWAS Catalog accessions GCST006414 and GCST006061; CellxGene heart atlas). See the Data Availability statement in the manuscript.

---

**Supplementary Figure S1. STROBE-MR participant and data flow.** Flow of intron clusters, significant splicing genes, candidate instruments, harmonised instruments and tiered estimates from GTEx v8 heart sQTLs to the tiered MR analysis against FinnGen R11 I9_AF.

**Supplementary Figure S2. Transcriptome-wide sQTL MR estimates.** Volcano-style plots of all gene–tissue estimates (x: MR estimate, log-OR per 1.0 SD; y: −log₁₀ MR p) for atrial appendage and left ventricle, with Bonferroni-passing single-instrument associations highlighted.

**Supplementary Figure S3. Leave-one-out stability, Tier A.** Leave-one-out estimates (blue) against the full IVW estimate (orange diamond) per Tier A gene, per tissue.

**Supplementary Figure S4. Cross-tissue estimate consistency.** Atrial appendage versus left ventricle MR estimates (log-OR per 1.0 SD) for all genes with estimates in both tissues, coloured by expression-side class; dashed line, identity.

**Supplementary Figure S5. Expression-side comparison of splice-only and eGene classes.** Class composition of the 203 candidates and Fisher enrichment odds ratios of the three gene sets in the full six-region atlas atrial cells.

**Supplementary Figure S6. Cell-type enrichment across the full atrial atlas.** High-expression enrichment (Fisher odds ratios) of the three gene sets across atrial cell types (left and right atrium); asterisks: q < 0.05 within set across types.

**Supplementary Figure S7. Ventricular control.** Four-class focus enrichment in the ventricular compartments (371,897 cells), reproducing the pan-atrial pattern.

**Supplementary Figure S8. Left–right atrial consistency.** Cell-type enrichment odds ratios in left atrium versus right atrium; per-cell-type expression Spearman between the two compartments: median 0.94 (range 0.74–0.99, n = 26 cell types).

## Supplementary tables

- **Supplementary Table 1.** Tier A multi-instrument results and sensitivity estimators (IVW, weighted median, MR-Egger with intercept, weighted mode, Cochran’s Q, leave-one-out sign-flip, Steiger direction, multiple-testing columns), per tissue.
- **Supplementary Table 2.** Independent replication layers: per-instrument and gene-level results for Nielsen (author-provided columns) and Roselli (non-palindromic subset).
- **Supplementary Table 3.** Per-gene minimum detectable OR (80% power, Bonferroni-adjusted alpha), all 4,607 gene-tissue estimates.
- **Supplementary Table 4.** Host gene panel: 82 AF-relevant genes with altered splicing without expression change (preliminary rMATS dataset), their instruments, tiers, estimates, replication and classification.
- **Supplementary Table 5.** Expression-side classification of the 203 candidate genes, with per-gene eQTL lead-variant AF associations.
- **Supplementary Table 6.** Pleiotropy-region annotation (AF-locus ±1 Mb, HLA, ABO) of all harmonised instruments.

